# Quantitative ADC within high-suspicion PI-RADS lesions: differences between PI-RADS 4 and 5 categories – a retrospective single-center study

**DOI:** 10.64898/2026.12.03.26369486

**Authors:** Iva Hoika Bublíková, Oto Slowik, Radim Krupička

## Abstract

**Background:** Prostate cancer (PC) diagnosis relies on reliable biomarkers for risk stratification and treatment planning. Magnetic resonance imaging (MRI), particularly diffusion-weighted imaging and the apparent diffusion coefficient (ADC), plays a central quantitative role in PC evaluation. This study evaluated the relationship between ADC and Prostate Imaging Reporting and Data System (PI-RADS) categories, as well as the association between ADC and prostate-specific antigen (PSA), in a high-suspicion cohort.

**Methods:** A retrospective single-center analysis was performed on 83 patients with PI-RADS 4 and 5 lesions who underwent 1.5 T prostate MRI between January and December 2022. ADC and PSA were compared between categories using Welch’s t-test and non-parametric methods, and the association between ADC and PSA was assessed using Spearman’s rank correlation.

**Results:** ADC values were significantly lower in PI-RADS 5 than in PI-RADS 4 lesions (mean 585.2 vs. 670.6 × 10^−6^ mm^2^/s; p = 0.024 after Bonferroni correction), with a moderate effect size (Cohen’s d = 0.54) but overlap between categories (AUC 0.67), indicating that ADC reflects increasing radiological suspicion even within the high-suspicion spectrum. PSA tended to be higher in PI-RADS 5 lesions, but the difference did not reach statistical significance (p = 0.061), and no significant association was observed between ADC and PSA (Spearman’s ρ = −0.07; Bonferroni-corrected p = 1.000).

**Conclusions:** In the absence of a histopathological reference standard, these findings support ADC as a complementary quantitative descriptor of radiological suspicion within PI-RADS 4 and 5 lesions rather than as a marker of tumor aggressiveness; validation against histopathology is required.

## Background

Prostate cancer (PC) remains one of the most common malignancies among men worldwide [1,2]. Projections suggest that the annual number of new cases will nearly double by 2040, driven primarily by population ageing and growth [3]. Early and accurate diagnosis of clinically significant disease remains essential for appropriate treatment planning, which highlights the importance of reliable diagnostic and prognostic biomarkers.

In recent years, magnetic resonance imaging (MRI) has become a key diagnostic method in the detection, localization, and risk stratification of PC [4–7]. MRI combines morphological with functional sequences of prostate tissue and plays a key role in clinical decision-making [8,9].

Diffusion-weighted imaging (DWI), special sequence of MRI, provides quantitative information through the apparent diffusion coefficient (ADC), which reflects the degree of water molecule diffusion within tissues [5]. Malignant prostate lesions typically show restricted diffusion due to higher cellular density, resulting in lower ADC values compared to normal tissue [5]. Therefore, ADC can provide additional information about tissue characteristics and may be useful in assessing tumor aggressiveness [8].

The Prostate Imaging Reporting and Data System (PI-RADS) was developed to standardize the acquisition, interpretation, and reporting of prostate MRI. PI-RADS has been validated in selected research cohorts with imaging experts; however, prospective studies in routine clinical practice demonstrate considerable variability in diagnostic performance, with radiologist experience being among the most important contributing factors [10]. PI-RADS scoring is widely used in clinical practice to assess the likelihood of clinically significant PC. However, while PI-RADS is primarily based on qualitative and semi-quantitative assessment, ADC represents a fully quantitative parameter that may enhance diagnostic accuracy. The integration of quantitative metrics into PI-RADS is an active area of research, but it is limited by the variability of ADC measurements across scanners, protocols and software [11]. Importantly, DWI is the dominant sequence for scoring peripheral zone lesions in PI-RADS v2.1, so ADC and PI-RADS category are not independent of each other. However, the distinction between categories 4 and 5 is based on lesion size (≥ 1.5 cm) or definite extraprostatic extension or invasive behavior rather than on the degree of diffusion restriction, and absolute ADC values are not part of the scoring [12].

Prostate-specific antigen (PSA) remains one of the most commonly used biomarkers in PC diagnostics [13]. However, PSA levels are not tumor-specific and can be affected by various non-malignant conditions, such as benign prostatic hyperplasia or inflammation, which may limit its specificity [14,15].

There is currently no single biomarker that can reliably and consistently identify clinically significant PC. For this reason, attention is increasingly focused on quantitative imaging parameters such as ADC, particularly in high-risk PI-RADS categories. In this study, we therefore focus on PI-RADS 4 and 5 lesions. Both categories usually lead to targeted biopsy, but lesions within them are heterogeneous, and it remains unclear whether quantitative ADC differs between the two categories beyond the size-based criterion that separates them. Previous studies have analyzed ADC across the full range of PI-RADS categories [16–21], more recent studies have shown that quantitative ADC may be particularly informative within the high-suspicion categories, especially PI-RADS 4 [22,23], whereas a direct quantitative comparison between PI-RADS 4 and PI-RADS 5 lesions has received little attention.

The aim of this study was to evaluate the relationship between ADC values and PI-RADS categories, as well as their association with PSA levels. We hypothesized that (1) ADC values would be significantly lower in PI-RADS 5 lesions compared to PI-RADS 4, and (2) ADC values would be associated with PSA levels.

## Methods

### Study design and patients

A quantitative retrospective study was conducted on a cohort of male patients who underwent prostate MRI at the Department of Radiology and Nuclear Medicine, Faculty Hospital Kralovske Vinohrady (FNKV), Prague between January and December 2022. A total of 365 patients were initially evaluated. From this cohort, patients were selected based on the Prostate Imaging Reporting and Data System version 2.1 (PI-RADS v2.1), specifically those with a score of 4 (high likelihood of clinically significant PC) or 5 (very high likelihood). 90 patients met these criteria. (Exclusion criteria: non-diagnostic DWI/ADC maps, MRI session not finished properly.)

Seven patients were excluded due to incomplete data: missing PSA values. The final dataset used for analysis consisted of 83 patients. The overall imaging workflow of the study is summarized in Fig. 1.

**Fig 1.**
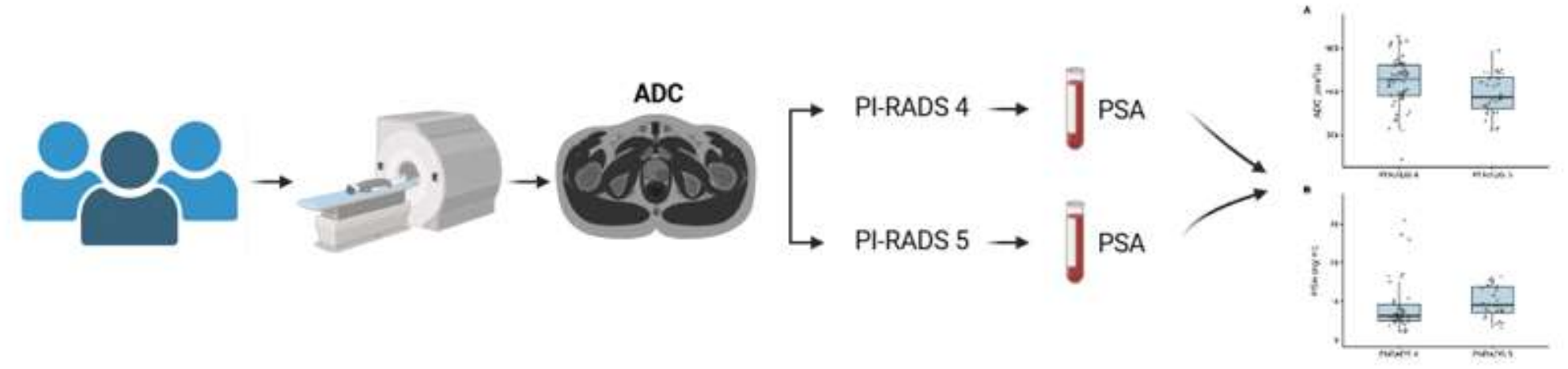
Study design and workflow. Patients with suspected prostate cancer underwent multiparametric MRI with ADC map generation. Lesions were classified as PI-RADS 4 or PI-RADS 5, and PSA levels were obtained for both groups. Created with BioRender.com/88gcewq, exported under a BioRender Publication License.

### Data collection and ADC measurement

Clinical and imaging parameters collected for each lesion included patient age at the time of examination, serum PSA, and mean ADC. Serum PSA was typically measured as part of preventive screening and recorded in the electronic health record; an elevated value was the reason for referral to MRI. The PSA value recorded before the MRI examination was used, and the interval between PSA sampling and MRI was typically approximately three weeks, corresponding to the waiting time for the examination. ADC values were measured manually by one reader, a radiographer, under the supervision of a radiologist, who was aware that all lesions belonged to PI-RADS category 4 or 5 but was not aware of the individual category of each lesion during measurement. The lesion was identified on the ADC map with reference to the T2-weighted and high-b-value DWI images, and a single freehand region of interest (ROI) was drawn on the axial slice showing the largest lesion area, covering as much of the lesion as possible while excluding its margins to minimize partial-volume effects from surrounding tissue. The mean ADC within the ROI was recorded; no automatic or semi-automatic segmentation was used. To verify the stability of the measurements, each lesion was measured twice, once using syngo.via and once using FONS (Siemens Healthineers); the syngo.via values were used for the analysis.

### MRI acquisition

All MRI examinations were performed using a 1.5 T system (Siemens Sola) with a phased-array surface coil. The imaging protocol included T2-weighted imaging in sagittal and axial planes, T1-weighted imaging in the axial plane, diffusion-weighted imaging (DWI), and dynamic contrast-enhanced imaging. DWI images were acquired in the axial plane using two b-values (50 and 800 s/mm^2^) (in accordance with the PI-RADS v2.1 technical recommendations [12]) with the following parameters: repetition time 3610 ms, echo time 56 ms and 88 ms, slice thickness 4.0 mm, field of view 200 mm, and voxel size 0.9 × 0.9 × 3.0 mm. ADC maps were generated using a monoexponential model. PI-RADS v2.1 categories were taken from the clinical MRI reports.

### Statistical analysis

Continuous variables were reported as mean ± standard deviation (SD) and range, or median with interquartile range (IQR), as appropriate. Normality was assessed separately within each PI-RADS group using the Shapiro–Wilk test, complemented by visual inspection of histograms and boxplots, and homogeneity of variances was assessed using Levene’s test. ADC values were compared between PI-RADS 4 and PI-RADS 5 lesions using Welch’s t-test, which does not assume equal variances; the mean difference is reported with its 95% confidence interval (CI) and the effect size as Cohen’s d with 95% CI. The ability of ADC to discriminate between the two categories was summarized descriptively as the area under the receiver operating characteristic curve (AUC) with a DeLong 95% CI; because PI-RADS category is not a histopathological reference standard, no diagnostic cut-off was derived. The association between ADC and PSA values was assessed using Spearman’s rank correlation coefficient. A Bonferroni correction was applied to the two primary analyses (ADC vs. PI-RADS category and ADC vs. PSA) by multiplying the raw p-value from each test by the number of comparisons (k = 2, capped at 1.000); a Bonferroni-corrected p-value < 0.05 was considered statistically significant. The relationship between PSA values and PI-RADS category was evaluated as a secondary exploratory analysis using the Wilcoxon rank-sum test, without correction for multiple comparisons. An exploratory multivariable logistic regression analysis was performed to evaluate whether ADC remained associated with PI-RADS category after adjustment for age. PI-RADS category (4 versus 5) was used as the dependent variable, while ADC and age were included as predictors. All statistical tests were two-sided. No a priori sample size calculation was performed, as all consecutive eligible examinations from the study period were included; instead, a sensitivity power analysis was used to estimate the minimum effect size detectable with the available group sizes. Statistical analysis was performed using R v.4.5.1 and RStudio v2025.05.1.

## Results

A total of 83 patients were included in the final analysis, comprising 52 (63%) with PI-RADS 4 lesions and 31 (37%) with PI-RADS 5 lesions. The mean age of the overall cohort was 68.5 ± 7.5 years (range 49–85); patients with PI-RADS 4 lesions were slightly younger on average (66.7 ± 6.9 years, range 53–80) compared to those with PI-RADS 5 lesions (69.7 ± 7.8 years, range 49–85). Baseline characteristics are summarized in Table 1.

**Table 1.** Baseline characteristics and comparison of ADC and PSA between PI-RADS 4 and PI-RADS 5 lesions.

| **Variable** | **PI-RADS 4 (n = 52)** | **PI-RADS 5 (n = 31)** | **Test** | **p-value** |
|---|---|---|---|---|
| Age (years) | 66.7 ± 6.9 | 69.7 ± 7.8 | Welch's t-test | 0.255<sup>c</sup> |
| ADC (10<sup>−6</sup> mm<sup>2</sup>/s) | 670.6 ± 170.4 | 585.2 ± 138.6 | Welch's t-test<sup>a</sup> | 0.024* |
| PSA (ng/mL) | 6.0 (4.79–8.36) | 8.19 (5.93–16.70) | Wilcoxon<sup>b</sup> | 0.061<sup>c</sup> |

Age and ADC presented as mean ± SD; PSA presented as median (IQR)
<sup>a</sup> Welch's t-test; normality assessed within each group (Shapiro–Wilk p = 0.141 and p = 0.301)
<sup>b</sup> Wilcoxon rank-sum test
<sup>c</sup> Unadjusted p-value; secondary exploratory analysis, no correction applied
\* Bonferroni-corrected p-value (raw p-value × 2, capped at 1.000); significance threshold p < 0.05

ADC values were approximately normally distributed within both groups (Shapiro–Wilk p = 0.141 for PI-RADS 4 and p = 0.301 for PI-RADS 5; visual assessment of histograms and boxplots), and variances did not differ significantly between groups (Levene’s test p = 0.542). The overall mean ADC was 633.5 ± 157.2 × 10^−6^ mm^2^/s (range 133–984 × 10^−6^ mm^2^/s) and most values concentrated between 500 and 800 × 10^−6^ mm^2^/s. PSA values demonstrated greater variability, with a mean of 9.0 ± 6.6 ng/mL (range 1.84–32.66 ng/mL) and a right-skewed distribution confirmed by the Shapiro–Wilk test (p < 0.05). Outliers were identified in the PSA dataset; however, these values were retained, as they represent clinically valid laboratory measurements rather than measurement errors.

ADC values were significantly lower in PI-RADS 5 lesions compared to PI-RADS 4 lesions (585.2 ± 138.6 vs. 670.6 ± 170.4 × 10^−6^ mm^2^/s; Welch’s t-test, p = 0.024 after Bonferroni correction), supporting the assumption that higher PI-RADS category is associated with more restricted diffusion (Table 1, Fig. 2A). The mean difference between groups was 85.3 × 10^−6^ mm^2^/s (95% CI 19.3–151.4 × 10^−6^ mm^2^/s), corresponding to a moderate effect size (Cohen’s d = 0.54, 95% CI 0.10– 0.97). Despite this statistically significant difference, a partial overlap between groups was noted, indicating that ADC values alone may not be sufficient to fully discriminate between PI-RADS 4 and PI-RADS 5 lesions at the individual patient level. Consistent with this overlap, the ability of ADC to discriminate between PI-RADS 4 and PI-RADS 5 lesions was modest (AUC 0.67, 95% CI 0.55–0.78); no diagnostic threshold was derived.

**Fig 2.**
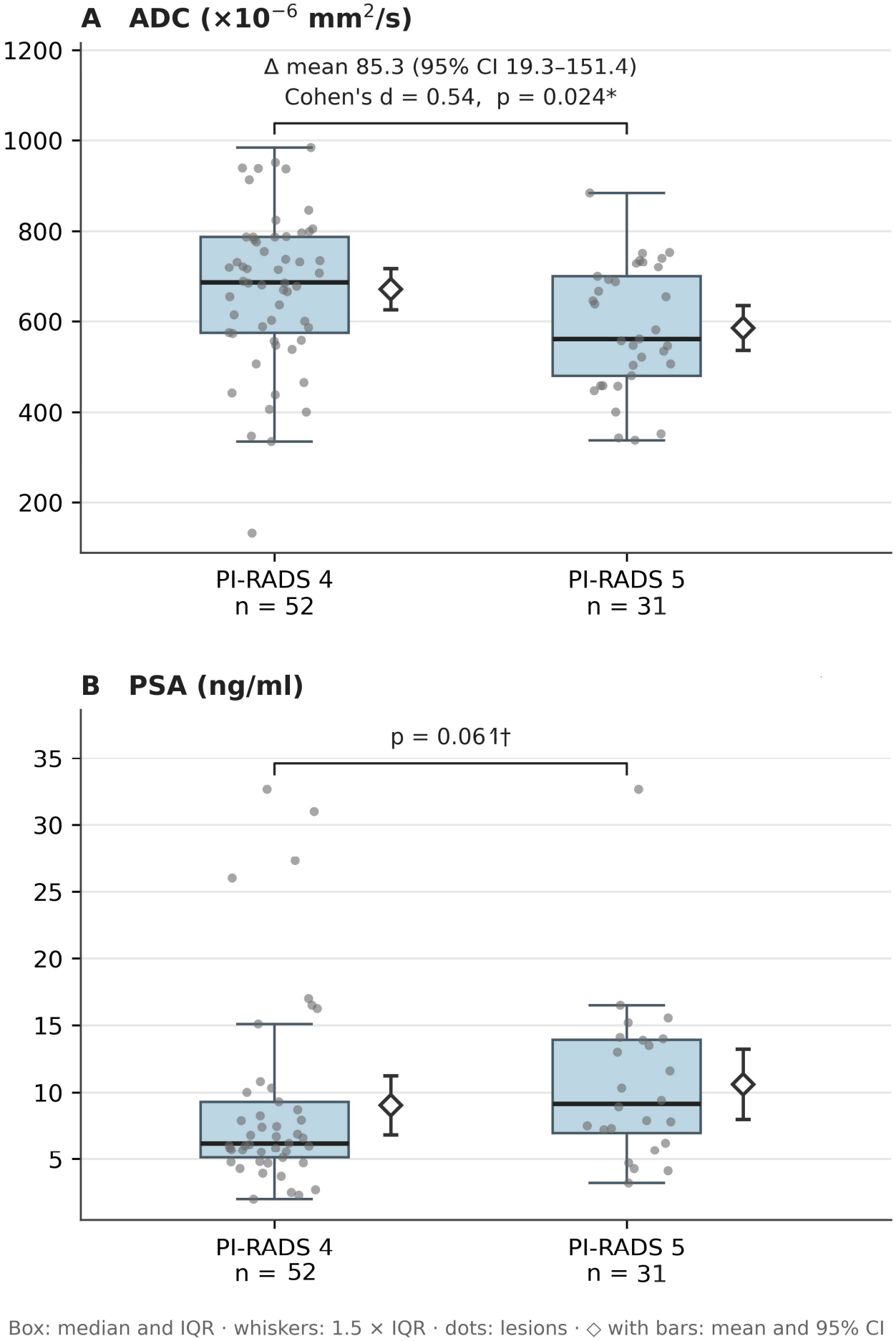
ADC and PSA values according to PI-RADS category. (A) ADC values; (B) PSA values. n denotes the number of lesions with available data. Boxes represent interquartile range, horizontal lines indicate median, and whiskers extend to 1.5× IQR. Individual data points are shown as jittered dots. In panel A, the mean difference between groups was 85.3 × 10^−6^ mm^2^/s (95% CI 19.3–151.4; Cohen’s d = 0.54). * Welch’s t-test, Bonferroni-corrected p-value (raw p-value × 2, capped at 1.000; significance threshold p < 0.05). † Wilcoxon rank-sum test, unadjusted p-value; secondary exploratory analysis. No reference threshold is shown, as no validated ADC cut-off exists for this distinction.

No significant correlation was found between ADC and PSA values (Spearman’s ρ = −0.07; p = 1.000 after Bonferroni correction).

As a secondary finding, PSA values did not differ significantly between PI-RADS 4 and PI-RADS 5 groups (median 6.0, IQR 4.79–8.36 ng/mL vs. median 8.19, IQR 5.93–16.70 ng/mL; p = 0.061). PSA values thus tended to be higher in the PI-RADS 5 group, but the difference did not reach statistical significance in this cohort (Table 1, Fig. 2B).

In an exploratory multivariable logistic regression model adjusted for age, ADC remained significantly associated with PI-RADS category (OR = 0.997 per × 10^−6^ mm^2^/s increase, 95% CI 0.994–0.999, p = 0.022), whereas age was not a significant predictor (OR = 1.04, 95% CI 0.97–1.11, p = 0.257). Expressed on a clinically interpretable scale, a 100 × 10^−6^ mm^2^/s increase in ADC corresponded to approximately 29% lower odds of a PI-RADS 5 lesion. Because DWI contributes to PI-RADS scoring, this model describes the association between ADC and the assigned category and should not be interpreted as independent prediction.

## Discussion

PC remains a major diagnostic and public health challenge, and the identification of robust imaging biomarkers is increasingly important for improving risk stratification and treatment selection [4,14]. In the present study, ADC values differed significantly between PI-RADS 4 and PI-RADS 5 lesions, with lower values observed in the higher PI-RADS category. This finding indicates that quantitative ADC varies meaningfully even among lesions that are already considered highly suspicious for clinically significant PC. Lower ADC values are generally associated with higher cellular density and restricted diffusion; however, because histopathological confirmation was not available in this study, our data do not allow any conclusion about tumor grade or aggressiveness, and the difference observed here should be interpreted as a difference in radiological suspicion. While PI-RADS is based on structured qualitative image interpretation, ADC reflects tissue microstructure in a quantitative manner. These approaches may therefore provide complementary information when interpreted together.

An important consideration is that PI-RADS is not an independent reference standard for ADC. DWI and the ADC map are the dominant sequences for scoring peripheral zone lesions, so a lower ADC in PI-RADS 5 lesions are, to some extent, expected, and the association observed here is partly circular; it cannot be regarded as external validation of ADC. At the same time, the distinction between PI-RADS 4 and 5 relies on lesion size or extraprostatic extension rather than on absolute ADC values, which are not part of the scoring [12]. The observed difference therefore indicates that the categorical assignment is accompanied by a measurable quantitative gradient in diffusion restriction. Whether these gradient carries information beyond lesion size could not be tested, because lesion size was not recorded.

We deliberately focused on PI-RADS 4 and 5 lesions. Although both categories represent a high likelihood of clinically significant disease and usually lead to targeted biopsy, the category assigned may influence the prioritization of biopsy, the choice of target when several lesions are present, and subsequent staging considerations. Our findings may be particularly relevant in borderline or heterogeneous lesions, where diagnostic confidence is often limited. Although PI-RADS provides a standardized framework for lesion interpretation, reader dependence remains an inherent limitation, especially in intermediate categories where imaging features partially overlap [24–26]. In this context, the observed variation in ADC values suggests that quantitative parameters may help refine the assessment of lesions that are otherwise already classified as high risk [10]. This may be particularly valuable in clinical situations where additional quantitative information could support biopsy targeting, prioritization, or multidisciplinary decision-making.

Our findings are consistent with previously published studies reporting an association between ADC values and PI-RADS score, with lower ADC values observed in lesions with higher PI-RADS categories. Several studies have reported similar trends [16–21], supporting the role of ADC as a quantitative imaging biomarker. Consistent with these findings, our results confirm a decreasing trend in ADC values with increasing PI-RADS score. However, absolute ADC values remarkably varied across studies. This discrepancy is not unexpected, as ADC measurements depend on many technical and methodological factors, including magnetic field strength, choice of b values, scanner vendor, and post-processing approach. These differences highlight the importance of caution when comparing absolute ADC values across studies and underscore the need for further standardization before ADC can be reliably applied as a universal clinical benchmark. Differences in ROI methodology contribute to this variability; for example, some studies measure the darkest part of the lesion rather than the mean ADC over the largest lesion area [23]. To overcome the limited transferability of absolute ADC thresholds, categorical “diffusion levels” have recently been proposed [23].

The partial overlap in ADC values observed between the two PI-RADS categories warrants careful interpretation. This phenomenon is not unique to our study — considerable overlap among ADC groups has been reported even when differences between groups were statistically significant [27]. In our cohort, ADC differed between categories at the group level, but its discriminative ability was modest (AUC 0.67, 95% CI 0.55–0.78). ADC values are not quantitatively assessed within the PI-RADS system, and quantification may offer additional information beyond qualitative DWI assessment [28]. Therefore, ADC should be interpreted as a complementary quantitative parameter rather than a standalone diagnostic threshold at the individual patient level. In line with this, and as the reference standard in this study is a radiological category rather than histopathology, we did not derive an ADC cut-off from the present data, as such a threshold could not be considered clinically valid.

In contrast, no significant correlation was observed between ADC and PSA values in our cohort (Spearman’s ρ = −0.07, p = 1.000 after Bonferroni correction). As a secondary exploratory finding, PSA values tended to be higher in the PI-RADS 5 group, but the difference did not reach statistical significance (p = 0.061). The absence of a significant correlation does not demonstrate that ADC and PSA are independent, and a larger cohort would be needed to detect a weak association. PSA is a widely used clinical marker but is influenced by several non-malignant factors, including prostate volume, inflammation, and benign hyperplasia [29,30]. As a result, PSA alone may have limited discriminatory value within high-suspicion MRI lesion categories, and parameters such as PSA density may provide a more refined assessment in future studies.

Several limitations of this study should be acknowledged. The most important is the absence of a histopathological reference standard. Biopsy results, including Gleason score or ISUP grade group, could not be obtained for the analyzed cohort: the study was conducted retrospectively using radiology department records, histopathological results are stored in a separate information system that was not accessible for this study, and a proportion of patients had been referred from external institutions, so histopathology would not have been available for the whole cohort. We therefore cannot determine whether the PI-RADS 4 and 5 lesions contained clinically significant cancer, and lower ADC values may also reflect benign conditions such as prostatitis, fibrosis, or stromal hyperplasia, as well as artifacts. For this reason, our findings describe the relationship between ADC and radiological suspicion and must not be interpreted as evidence that ADC reflects tumor aggressiveness. Second, no a priori sample size calculation was performed, because all consecutive eligible examinations from the study period were included. A sensitivity power analysis indicated that, with the available group sizes (52 vs. 31) and a Bonferroni-adjusted two-sided α of 0.025, the study had 80% power to detect effects of Cohen’s d ≥ 0.69; the observed effect was statistically significant, but its confidence interval was wide (0.10–0.97), and its magnitude should be confirmed in larger cohorts. Third, all ADC measurements were performed by a single reader, so inter-observer variability could not be assessed. Fourth, lesion zone and size were not recorded, so zone-specific differences in ADC and the contribution of lesion size to the observed difference could not be assessed, and the exact interval between PSA sampling and MRI was not recorded for individual patients; the software versions and whether geometric distortion correction was applied to the DWI data could not be determined; and although the ROI excluded lesion margins, the exclusion of hemorrhage, necrosis or artifacts was not systematically documented. Fifth, ADC was derived from a monoexponential model using two b-values, as recommended by PI-RADS v2.1 for clinical practice; advanced diffusion models such as intravoxel incoherent motion or diffusion kurtosis imaging require additional b-values and were beyond the scope of this retrospective study. Finally, the retrospective single-center design limits generalizability and does not allow control over all potentially relevant confounders. Future research should build on these findings by including larger and more diverse patient cohorts, ideally with histopathological confirmation and external validation. It would also be valuable to explore zone-specific ADC behavior, investigate PSA density together with ADC, and standardize protocol acquisitions and ROI methodology across studies.

Future studies should also assess the inter-reader reproducibility of ADC measurements and evaluate whether advanced diffusion models provide information beyond conventional ADC.

In conclusion, the present results reinforce the role of ADC as a meaningful quantitative correlate of lesion suspicion on prostate MRI. The statistically significant difference between PI-RADS 4 and PI-RADS 5 lesions supports the hypothesis that lower ADC values are associated with higher radiological suspicion. Rather than treating ADC as an isolated parameter, our findings favor its interpretation as part of an integrated MRI-based assessment, where it may complement PI-RADS assessment; its clinical value will need to be established against histopathology.

## Conclusions

ADC values were significantly lower in PI-RADS 5 lesions compared to PI-RADS 4, supporting their association with higher radiological suspicion. Despite a statistically significant group-level difference, partial overlap between categories suggests that ADC should not be used as a standalone discriminator at the individual patient level. ADC may therefore serve as a complementary quantitative descriptor within an integrated multiparametric MRI evaluation; whether it adds diagnostic value beyond PI-RADS for clinically significant prostate cancer requires validation against histopathology.

## Data Availability

All data produced in the present study are available upon reasonable request to the authors.

## Acknowledgements

Not applicable.

## Authors’ contributions

Conceptualization: IB, OS; methodology: OS, RK; software: IB; validation: OS, RK; formal analysis: IB; investigation: IB, OS; resources: OS; writing – original draft preparation: IB; writing – review and editing: IB, OS, RK; visualization: IB; supervision: RK; funding acquisition: RK. All authors read and approved the final manuscript.

## Data availability

The datasets analysed during the current study are not publicly available due to patient privacy and ethical restrictions, as the ethical approval did not permit external data sharing.

## Declarations

### Ethics approval and consent to participate

The study was conducted in accordance with the Declaration of Helsinki and approved by the Institutional Review Board of Palacký University Olomouc (reference number UPOL-187148/FZV-2023, date of approval 7 August 2023). Ethical approval was obtained through the corresponding author’s academic affiliation with Palacký University Olomouc at the time of the study; the corresponding author’s affiliation has since changed, as reflected in the author affiliations listed above. Patient data were retrospectively collected at the Department of Radiology and Nuclear Medicine, Faculty Hospital Kralovske Vinohrady (FNKV), Prague. The need for informed consent was waived due to the retrospective nature of the study.

## Abbreviations

ADC: Apparent diffusion coefficient
AUC: Area under the receiver operating characteristic curve
CI: Confidence interval
DWI: Diffusion-weighted imaging
FNKV: Faculty Hospital Kralovske Vinohrady
IQR: Interquartile range
ISUP: International Society of Urological Pathology
MRI: Magnetic resonance imaging
OR: Odds ratio
PC: Prostate cancer
PI-RADS: Prostate Imaging Reporting and Data System
PSA: Prostate-specific antigen
ROI: Region of interest
SD: Standard deviation

## References

1. Reisæter LAR, Fütterer JJ, Losnegård A, Nygård Y, Monssen J, Gravdal K, et al. Optimising preoperative risk stratification tools for prostate cancer using mpMRI. Eur Radiol. 2018;28:1016–26. 10.1007/s00330-017-5031-5.

2. Bergengren O, Pekala KR, Matsoukas K, Fainberg J, Mungovan SF, Bratt O, et al. 2022 update on prostate cancer epidemiology and risk factors—a systematic review. Eur Urol. 2023;84:191–206. 10.1016/j.eururo.2023.04.021.

3. James ND, Tannock I, N’Dow J, Feng F, Gillessen S, Ali SA, et al. The Lancet Commission on prostate cancer: planning for the surge in cases. Lancet. 2024;403:1683–722. 10.1016/S0140-6736(24)00651-2.

4. Varghese B, Chen F, Hwang D, Palmer SL, De Castro Abreu AL, Ukimura O, et al. Objective risk stratification of prostate cancer using machine learning and radiomics applied to multiparametric magnetic resonance images. Sci Rep. 2019;9:1570. 10.1038/s41598-018-38381-x.

5. Felker ER, Margolis DJ, Nassiri N, Marks LS. Prostate cancer risk stratification with magnetic resonance imaging. Urol Oncol. 2016;34:311–9. 10.1016/j.urolonc.2016.03.001.

6. Sánchez Iglesias Á, Morillo Macías V, Picó Peris A, Fuster-Matanzo A, Nogué Infante A, Muelas Soria R, et al. Prostate region-wise imaging biomarker profiles for risk stratification and biochemical recurrence prediction. Cancers (Basel). 2023;15:4163. 10.3390/cancers15164163.

7. Osses DF, Roobol MJ, Schoots IG. Prediction medicine: biomarkers, risk calculators and magnetic resonance imaging as risk stratification tools in prostate cancer diagnosis. Int J Mol Sci. 2019;20:1637. 10.3390/ijms20071637.

8. Ghai S, Haider MA. Multiparametric-MRI in diagnosis of prostate cancer. Indian J Urol. 2015;31:194–201. 10.4103/0970-1591.159606.

9. Bjurlin MA, Mendhiratta N, Wysock JS, Taneja SS. Multiparametric MRI and targeted prostate biopsy: improvements in cancer detection, localization, and risk assessment. Cent European J Urol. 2016;69:9–18. 10.5173/ceju.2016.734.

10. Taya M, Behr SC, Westphalen AC. Perspectives on technology: Prostate Imaging-Reporting and Data System (PI-RADS) interobserver variability. BJU Int. 2024;134:510–8. 10.1111/bju.16452.

11. Esengur OT, Stecko H, Stevenson E, Turkbey B. Toward a refined PI-RADS: the feasibility and limitations of more informative metrics in reviewing MRI scans. J Magn Reson Imaging. 2025;62:673–90. 10.1002/jmri.29754.

12. Scott R, Misser SK, Cioni D, Neri E. PI-RADS v2.1: what has changed and how to report. SA J Radiol. 2021;25:2062. 10.4102/sajr.v25i1.2062.

13. Gennaro KH, Porter KK, Gordetsky JB, Galgano SJ, Rais-Bahrami S. Imaging as a personalized biomarker for prostate cancer risk stratification. Diagnostics (Basel). 2018;8:80. 10.3390/diagnostics8040080.

14. Wang Z, Li Y, Zheng A, Gao J, Yuan W, Shen C, et al. Evaluation of a radiomics nomogram derived from fluoride-18 PSMA-1007 PET/CT for risk stratification in newly diagnosed prostate cancer. Front Oncol. 2022;12:1018833. 10.3389/fonc.2022.1018833.

15. Lojanapiwat B, Anutrakulchai W, Chongruksut W, Udomphot C. Correlation and diagnostic performance of the prostate-specific antigen level with the diagnosis, aggressiveness, and bone metastasis of prostate cancer in clinical practice. Prostate Int. 2014;2:133–9. 10.12954/PI.14054.

16. Jordan EJ, Fiske C, Zagoria R, Westphalen AC. PI-RADS v2 and ADC values: is there room for improvement? Abdom Radiol (NY). 2018;43:3109–16. 10.1007/s00261-018-1557-5.

17. Gaur S, Harmon S, Rosenblum L, Greer MD, Mehralivand S, Coskun M, et al. Can apparent diffusion coefficient values assist PI-RADS version 2 DWI scoring? A correlation study using the PI-RADSv2 and International Society of Urological Pathology systems. AJR Am J Roentgenol. 2018;211:W33–41. 10.2214/AJR.17.18702.

18. Lucarelli NM, Villanova I, Maggialetti N, Greco S, Tarantino F, Russo R, et al. Quantitative ADC: an additional tool in the evaluation of prostate cancer? J Pers Med. 2023;13:1378. 10.3390/jpm13091378.

19. Singh K, Gupta K, Thukral CL, Goyal P, Arora V, Singh I. PI-RADS v2 in Prostate Cancer and Correlation with T Staging, PSA Levels and ADC Values. Iran J Radiol. 23. prosinec 2017;15(1). doi:10.5812/iranjradiol.14038

20. Saini R, Vohra A, Jain A, Narula H, Kadyan H, Singh S. Correlation of multiparametric MRI (PIRADS grading) and apparent diffusion coefficient values in prostate tumor with Gleason score. Asian J Med Sci. 2023;14:156–60.

21. Westphalen AC, Fazel F, Nguyen H, Cabarrus M, Hanley-Knutson K, Shinohara K, et al. Detection of clinically significant prostate cancer with PI-RADS v2 scores, PSA density, and ADC values in regions with and without mpMRI visible lesions. Int Braz J Urol. 2019;45:713–23. 10.1590/S1677-5538.IBJU.2018.0768.

22. Bai X, Chen Y, Yuan L, Xu S, Zhu Z, Mo W, et al. Diagnostic performance of apparent diffusion coefficients for prostate cancer in patients with PI-RADS 4–5 lesions: a retrospective analysis. Ther Adv Urol. 2026;18:17562872261442021. 10.1177/17562872261442021.

23. Girometti R, Peruzzi V, Clauser P, Pötsch N, De Martino M, Isola M, et al. Diffusion levels for quantitative assessment of the apparent diffusion coefficient value in prostate MRI: a proof-of-concept bicentric study. Eur Radiol. 2025;35:6171–82. 10.1007/s00330-025-11547-8.

24. Song WH, Kim TU, Ryu HS, Yun MS, Park SW. Enhancement of inter-/intra-reader agreement using the Prostate Imaging Reporting and Data System version 2.1 for prostate cancer detection in magnetic resonance imaging/transrectal ultrasound software fusion prostate biopsy. Investig Clin Urol. 2025;66:405–15. 10.4111/icu.20250208.

25. Brembilla G, Dell’Oglio P, Stabile A, Damascelli A, Brunetti L, Ravelli S, et al. Interreader variability in prostate MRI reporting using Prostate Imaging Reporting and Data System version 2.1. Eur Radiol. 2020;30:3383–92. 10.1007/s00330-019-06654-2.

26. Hötker AM, Blüthgen C, Rupp NJ, Schneider AF, Eberli D, Donati OF. Comparison of the PI-RADS 2.1 scoring system to PI-RADS 2.0: impact on diagnostic accuracy and inter-reader agreement. PLoS One. 2020;15:e0239975. 10.1371/journal.pone.0239975.

27. Itou Y, Nakanishi K, Narumi Y, Nishizawa Y, Tsukuma H. Clinical utility of apparent diffusion coefficient (ADC) values in patients with prostate cancer: can ADC values contribute to assess the aggressiveness of prostate cancer? J Magn Reson Imaging. 2011;33:167–72. 10.1002/jmri.22317.

28. Meyer HJ, Wienke A, Surov A. Discrimination between clinical significant and insignificant prostate cancer with apparent diffusion coefficient – a systematic review and meta analysis. BMC Cancer. 2020;20:482. 10.1186/s12885-020-06942-x.

29. Heijnsdijk EAM, der Kinderen A, Wever EM, Draisma G, Roobol MJ, de Koning HJ. Overdetection, overtreatment and costs in prostate-specific antigen screening for prostate cancer. Br J Cancer. 2009;101:1833–8. 10.1038/sj.bjc.6605422.

30. Berenguer CV, Pereira F, Câmara JS, Pereira JAM. Underlying features of prostate cancer—statistics, risk factors, and emerging methods for its diagnosis. Curr Oncol. 2023;30:2300–21. 10.3390/curroncol30020178.

